# Perceived and Performance Fatigability, and Their Associations With Metacognitive Beliefs, in Older Veterans with Post-COVID-19 Fatigue

**DOI:** 10.64898/2026.12.22.26371150

**Authors:** R. Jamil Pugh, Omar M. Awan, Mary R. Lee, Andrew A. Guccione, Lynne S. Padgett, Alice S. Ryan, Jared M. Gollie

## Abstract

**Background:** Persistent fatigue is a common consequence of SARS-CoV-2 infection, yet the relationships among perceived fatigability, objective performance fatigability, and metacognitive beliefs remain poorly understood. This exploratory study examined these relationships in older U.S. Veterans with and without post-COVID-19 fatigue (PCF).

**Methods:** Eighteen Veterans aged ≥50 years with prior SARS-CoV-2 infection were categorized as having PCF (n = 7) or belonging to a referent group without persistent fatigue (REF; n = 11). Perceived mental and physical fatigability were assessed using the Pittsburgh Fatigability Scale, performance fatigability using an isotonic knee-extension fatigability index, and metacognitive beliefs using the Metacognitions Questionnaire-30. Standardized mean differences (SMDs) characterized between-group differences. Pearson correlations examined associations among study outcomes, and exploratory multiple linear regression models assessed associations between selected metacognitive domains and perceived mental fatigability after adjusting for group, with Holm correction for multiple testing.

**Results:** Veterans with PCF reported greater perceived mental (SMD = 0.93) and physical fatigability (SMD = 0.67) than REF participants, despite similar isotonic performance fatigability (SMD = 0.10). Large between-group differences were observed in dysfunctional beliefs concerning Cognitive Confidence (SMD = 1.45) and Uncontrollability and Danger (SMD = 1.03). Performance fatigability was not significantly correlated with perceived mental (r = −0.216, p = 0.389) or physical fatigability (r = −0.282, p = 0.257). After adjustment for group, Cognitive Confidence was positively associated with perceived mental fatigability (B = 1.767, 95% CI [0.324, 3.210], Holm-adjusted p = 0.039; R² = 0.441), whereas Uncontrollability and Danger was not.

**Conclusions:** Older Veterans with PCF exhibited greater perceived fatigability and more dysfunctional metacognitive beliefs despite comparable localized performance fatigability. After adjustment for group, reduced confidence in cognitive functioning was associated with perceived mental fatigability, suggesting that metacognitive beliefs warrant further investigation as potential contributors to persistent fatigue-related perceptions following COVID-19.

## INTRODUCTION

Post-COVID-19 condition (PCC) is characterized by new or persistent symptoms following SARS-CoV-2 infection that typically emerge or continue approximately 3 months after acute infection and cannot be explained by an alternative diagnosis.^1^ Fatigue, defined as the subjective experience of diminished physical or mental energy, is among the most frequently reported symptoms of PCC.^2,3^ Fatigue is shown to persist for months to years after SARS-CoV-2 infection and can substantially interfere with physical, cognitive, occupational, and daily functioning.^1,4–9^

The chronic presence of elevations in fatigue may predispose individuals with PCC to experience increased fatigability. Fatigability is distinct from fatigue and contextualizes responses to a defined physical or cognitive demand.^2,3,10–12^ Contemporary frameworks further distinguish performance fatigability, defined by an activity-induced decline in objectively measured performance, from perceived fatigability, which reflects sensations and perceptions regulating the anticipatory processing and performance of standardized activities.^12,13^ While these fatigability attributes may be related, they can be influenced by different physiological, perceptual, affective, motivational, cognitive, and task-specific factors.^12,13^ The distinction among fatigue, performance fatigability, and perceived fatigability may be particularly important in older adults because behavioral adaptations such as self-pacing or activity avoidance may reduce exposure to fatigue-provoking tasks, thereby obscuring fatigability when only general fatigue symptoms are assessed.^14,15^

Emerging evidence suggests that perceived fatigability and performance fatigability may be differentially affected in adults experiencing post-COVID-19 fatigue (PCF).^16–18^ Fietsam et al.^16^ reported greater perceived fatigability among individuals with persistent PCF compared to those without symptoms despite no corresponding group differences in performance fatigability. Similarly, Almeida et al.^17^ found that adults with PCC exhibited greater perceived fatigability when compared to healthy controls. However, in the latter study, adults with PCC also demonstrated reduced torque and work capacity and increased performance fatigability.^17^ When evaluating cognitive fatigability in adults with PCC, limited agreement among fatigue and perceived and performance cognitive fatigability was observed.^18^ These findings underscore the multitude of factors at play when attempting to understand the fatigue and fatigability in adults with PCC and suggest that the perceptions of fatigability following COVID-19 may not be inferred directly from objectively measured performance decline, supporting concurrent assessment of fatigue and perceived and performance fatigability dimensions.

Several recent theoretical frameworks have been proposed in an attempt to understand fatigue, perceived fatigability, and their interactions.^19–21^ Central to these frameworks is the concept of metacognition, which encompasses beliefs and processes involved in monitoring, interpreting, and regulating one’s own cognition and actions.^22,23^ Metacognitive processes may offer an explanation for how perceptions, feelings, and actions form from the interactions between the mind and body.^20,21^ Across medical conditions, dysfunctional metacognitive beliefs are associated with anxiety and depression.^24^ However, dysfunctional metacognitive beliefs including reduced confidence in cognitive functioning and beliefs concerning the need to control thoughts, are associated with fatigue severity and physical functioning in chronic fatigue syndrome, independent of anxiety and depression.^20,21,25^ Presently, however, it is unclear if metacognitive beliefs are altered in people with PCF.

Accordingly, the purpose of this exploratory study was to examine perceived fatigability, performance fatigability, and metacognitive beliefs in United States (U.S.) Veterans with and without PCF, and to explore associations among fatigability attributes and metacognitive beliefs.

## METHODS

### Study Design

This cross-sectional study compared U.S. Veterans with PCF with a referent group (REF) of U.S. Veterans with prior SARS-CoV-2 infection but without persistent fatigue. The study was approved by the Washington DC VA Medical Center (DC VAMC) Institutional Review Board (IRB) and Research and Development (R&D) Committees before research activities began (IRB #1728318). Participants were recruited using informational flyers and through the DC VAMC COVID-19 Clinic.

Eligibility required participants to be ambulatory (with or without a gait aid such as a cane or walker), aged 50 to 85 years, eligible to receive care at the DC VAMC, and to have a confirmed SARS-CoV-2 infection by polymerase chain reaction test, antibody test, or clinical diagnosis at least 3 months before enrollment. Participants assigned to the PCF group were identified by medical-chart review as having self-reported fatigue that was not present before SARS-CoV-2 infection. REF participants met the same inclusion criteria but had no documented persistent fatigue following SARS-CoV-2 infection. Exclusion criteria included SARS-CoV-2 diagnosis less than 3 months before enrollment, body mass index ≥40 kg/m², a clinical diagnosis of psychiatric disorder, dialysis, heart failure or other diagnosed cardiovascular disease, anticoagulant use, current cardiovascular rehabilitation, residence outside the metropolitan Washington, D.C. area, or uncontrolled cardiovascular, musculoskeletal, or other conditions that made participation unsafe.

### Experimental Protocol

Participants reported to the Skeletal Muscle Laboratory at the DC VAMC on two separate occasions. Visit 1 included informed consent, symptom-limited cardiopulmonary exercise testing (CPET), and completion of health questionnaires. Questionnaires were completed during one-on-one interviews with a research team member to quantify self-reported fatigue, perceived physical and mental fatigability, metacognitive beliefs, and negative emotional states. Visit 2 included functional and performance fatigability testing.

### Measurements

#### Perceived Fatigability

Perceived fatigability was evaluated using the Pittsburgh Fatigability Scale (PFS), a validated 10-item questionnaire, with each item rated separately for physical and mental fatigability, for older adults.^14^ Each item is rated from 0 (“no fatigue”) to 5 (“extreme fatigue”), yielding separate perceived mental and physical fatigability subscale scores ranging from 0 to 50, with higher scores indicating greater perceived fatigability.^14^ Perceived mental fatigability score of ≥13 indicates elevated perceived mental fatigability whereas a score of ≥15 indicates elevated perceived physical fatigability.^26^

Objective performance fatigability was assessed as the decline in torque during knee-extension contractions of the dominant limb (Biodex System 4 Pro, Biodex Medical, Shirley, NY, USA). Participants were seated in the dynamometer with the hips and knees flexed at 90° and secured with straps across the waist and chest to minimize extraneous movement. Participants were permitted to grasp handlebars alongside the chair. The protocol consisted of the following sequence: maximal voluntary isometric contraction (MVIC), 15 isotonic contractions, MVIC, 15 isotonic contractions, MVIC. During each MVIC, participants were instructed to contract the knee extensors “as fast and as hard” as possible and maintain the contraction for 5 seconds. Isotonic knee-extension contractions were performed at a resistance equal to 20% of the participant’s MVIC torque. Visual feedback of velocity and torque was displayed throughout testing. For the purposes of this study, performance fatigability is quantified as the change in isotonic knee extensor torque, and peak MVIC torque is reported as a measure of strength.

Unfiltered torque signals from both sets of isotonic contractions were exported for offline processing using MATLAB R2025a (The MathWorks, Inc., Natick, MA, USA). The peak concentric torque was identified for each repetition. Initial torque was defined as the mean of the three highest torque values achieved during the first five repetitions of the first set, and final torque as the mean of the last three complete repetitions of the second set. The isotonic fatigability index (FI) expressed final torque as a percentage of initial torque (**Eq. 1**). Thus, lower FI values indicate greater localized performance fatigability.

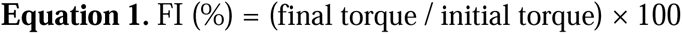

#### Metacognitive Beliefs

The Metacognitions Questionnaire-30 (MCQ-30) was administered to assess metacognitive beliefs. The MCQ-30 contains five domains: (a) Positive Beliefs About Worry, (b) Uncontrollability and Danger, (c) Cognitive Confidence, (d) Need for Control, and (e) Cognitive Self-Consciousness. Subscale scores were calculated for each domain, and an MCQ-30 total score was calculated by summing the five subscales. Higher scores indicate more dysfunctional metacognitive beliefs.^22^

#### Negative Emotional States

The Depression, Anxiety, and Stress Scale-21 (DASS-21) assesses the negative emotional states of depression, anxiety, and stress using 21 items rated on a 4-point Likert scale, with higher scores indicating greater symptom severity or frequency. Each subscale score was doubled for scoring comparability with the full DASS, and a DASS-21 total score was calculated as the sum of the three doubled subscale scores.^27^

#### Physical Function

Functional walking capacity was assessed using the 6-minute walk test (6MWT). The 6MWT was performed indoors over a flat, 12-m walkway free of obstructions. Participants were instructed to “safely walk as many laps as possible, as quickly as possible.” One staff member monitored time using a stopwatch while another tracked the number of laps completed during the 6-minute test. Additional communication was limited to standardize motivation across participants. Peak oxygen consumption (VO_2_peak) was determined from the symptom-limited CPET performed at Visit 1. CPET was performed on a treadmill using the Modified Bruce protocol.^28^ Breath-by-breath gas exchange was measured continuously during the CPET using breath-by-breath open circuit spirometry (COSMED USA Inc, Concord, CA, USA). Standard calibration was performed before participant preparation, in accordance with the manufacturer’s specifications. Each participant completed a 3-minute standing rest period prior to exercise initiation to obtain resting baseline values. Following the standing rest, participants completed successive 3-minute stages that increased in speed and/or grade until volitional exhaustion.

### Statistical Analysis

The exploratory nature of the study precluded the use of a formal power calculation for estimating sample size. Therefore, standardized mean differences (SMD) were used to examine potential differences between PCF and REF groups in demographic characteristics, fatigability outcomes, metacognitive beliefs, negative emotional states, and physical function.^29^ SMD provides an assessment of the amount of non-overlap in the distributions of two (or more) statistics (means, proportions) regardless of the number of participants in a study. SMDs were calculated as the absolute between-group mean difference divided by the pooled standard deviation, and between-group mean differences with 95% confidence intervals were estimated using Welch’s independent-samples t-tests. SMD of > 0.2 (or < −0.2) indicates about 15% non-overlap in distributions while a difference of 1.0 would indicate more than 50% non-overlap.

Pearson bivariate correlation coefficients (r) were calculated among perceived fatigability, performance fatigability as measured by the FI, metacognitive domains, emotional states, and physical function. Ninety-five percent confidence intervals (95% CI) for correlations were obtained using the Fisher z transformation. For correlations involving the FI, Spearman rank correlations and bias-corrected and accelerated (BCa) bootstrap confidence intervals (9,999 resamples) were examined as sensitivity analyses. Correlations were considered exploratory, and p-values were not adjusted for multiple comparisons. Two exploratory multiple linear regression models examined whether specific metacognitive domains were associated with perceived mental fatigability independent of group. Perceived mental fatigability was the dependent variable in both models. Uncontrollability and Danger and Cognitive Confidence were entered separately as predictors, with group included as a covariate (REF = 0, PCF = 1). To account for the two metacognitive predictor tests, p-values for the primary predictor in each model were adjusted using the sequential Holm procedure. Both unadjusted and Holm-adjusted p-values are reported. Regression assumptions were evaluated using residual diagnostics, including tests of normality and heteroskedasticity, variance inflation factors, and Cook’s distance. HC3 heteroskedasticity-consistent standard errors were examined as a sensitivity analysis. The magnitudes of the SMD and correlation coefficients of 0.2, 0.5, and 0.8 were interpreted as small, medium, and large, respectively.^30^

## RESULTS

**Figure 1** displays flow of participant screening and enrollment. Fifty-one Veterans were screened for eligibility. Twenty-nine were excluded before eligibility determination for the following reasons: age >85 years (n=5), age <50 years (n=5), dialysis (n=2), depressive disorder (n=1), schizophrenia (n=1), diagnosed cardiovascular disease (n=1), anticoagulant medication (n=1), cardiovascular rehabilitation (n=1), residence outside the metropolitan Washington, D.C. area (n=1), heart failure (n=1), lost communication or incorrect contact information (n=3), other reasons (n=4), and declining participation after screening (n=3). Of 22 eligible Veterans, we lost communication with one before enrollment, leaving 21 enrolled participants (PCF, n=8; REF, n=13). One REF participant did not return for the second testing visit and was excluded from final analysis. Three additional participants were excluded; one for not completing all required testing visits (REF), one for having no record of prior SARS-CoV-2 infection (REF), and one for having a BMI of ≥40 kg/m² (PCF). The final analytic sample included 11 REF participants and 7 PCF participants.

**Figure 1.**
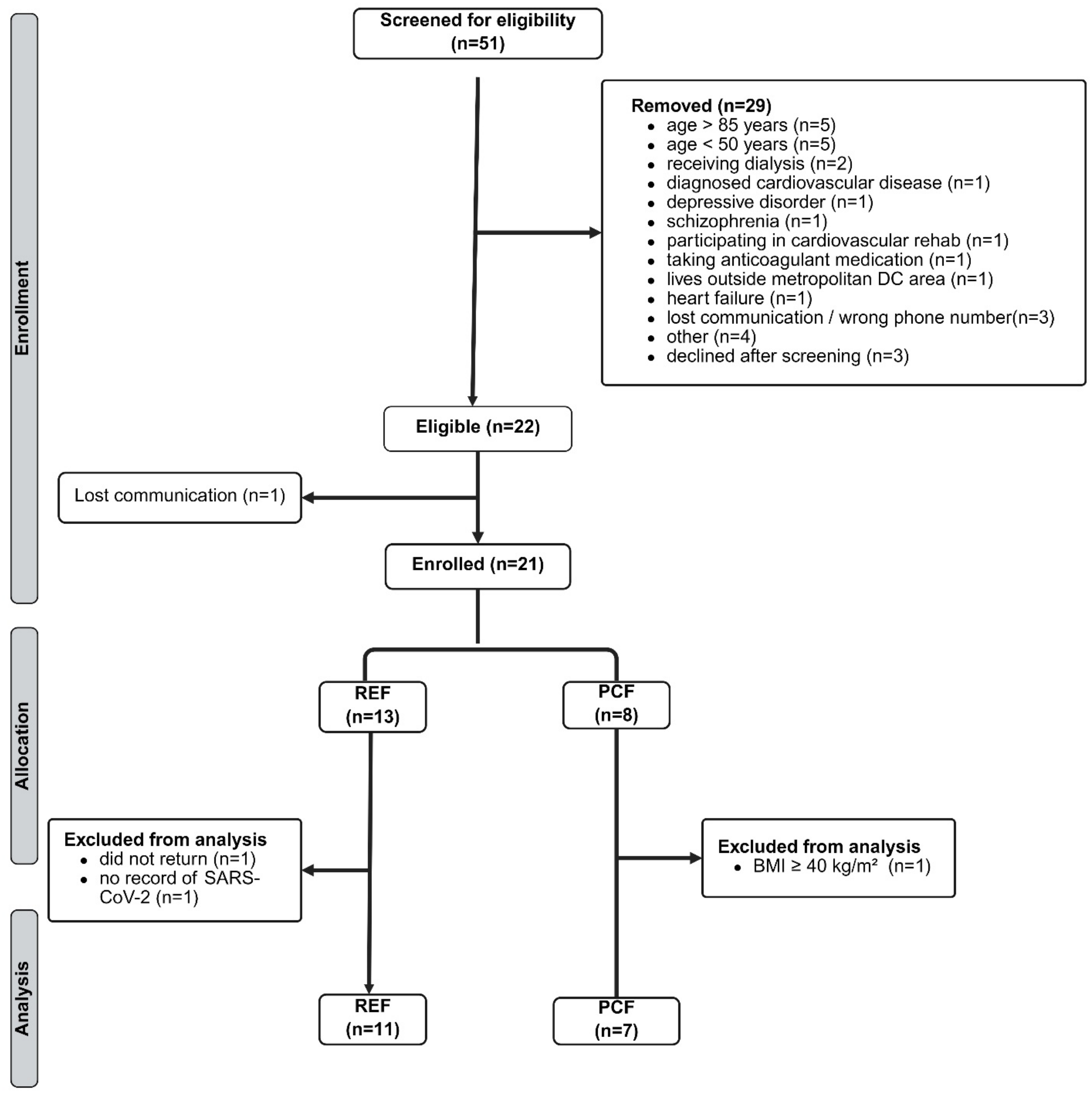
Participant flow through screening, enrollment, group classification, and analysis. Created with BioRender.com.

Participant characteristics are presented in **Table 1**. Mean age was slightly higher in PCF than in REF participants (73.6 ± 9.7 vs. 69.1 ± 10.3 years; SMD = 0.44). Large differences were present between PCF and REF participants in body weight (91.3 ± 16.0 vs. 78.9 ± 11.7 kg; SMD = 0.92) and BMI (30.4 ± 5.9 vs. 25.8 ± 3.4 kg/m²; SMD = 1.02).

**Table 1.**
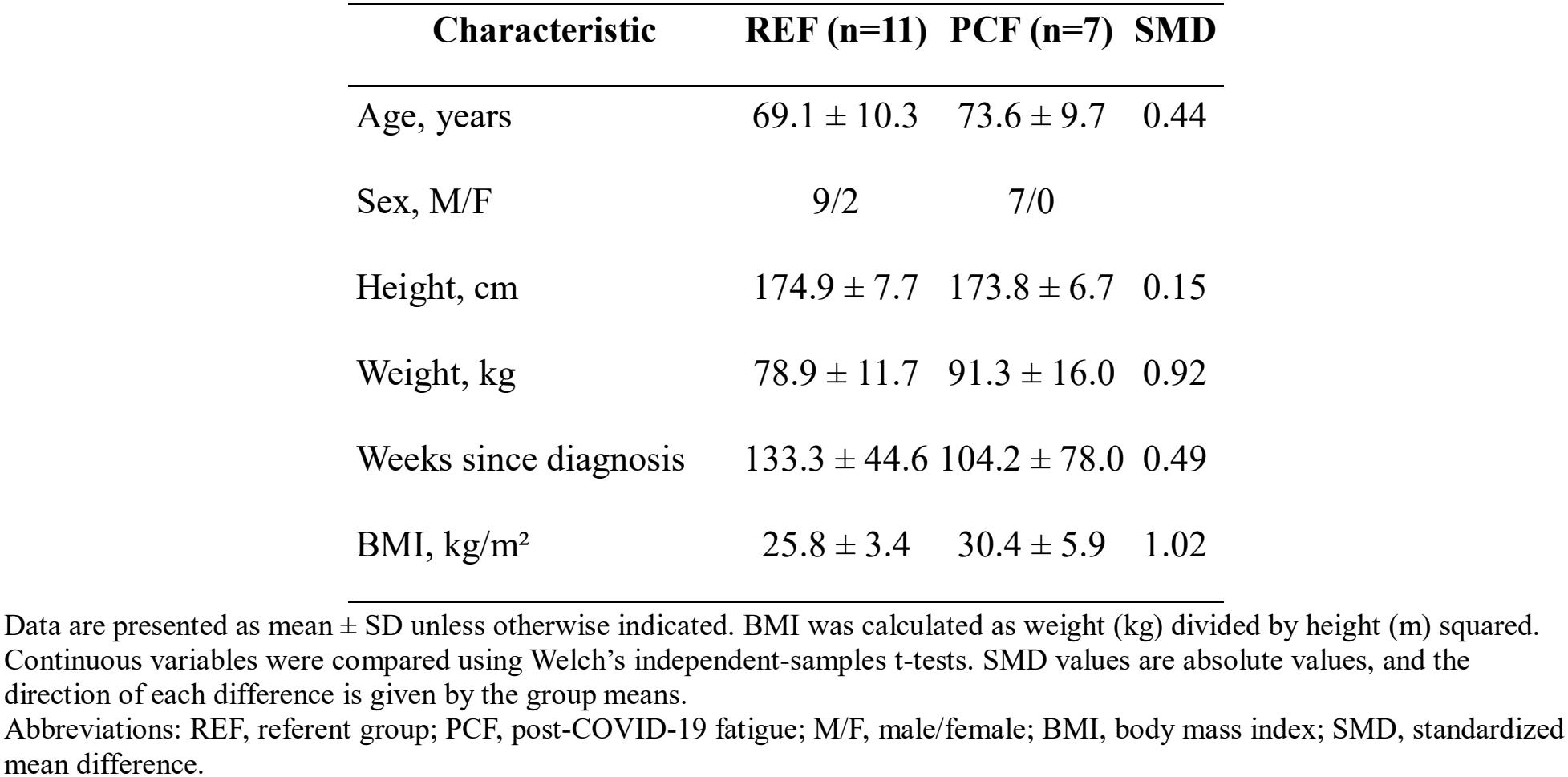
Participant characteristics.

### Group Comparisons

Medium-to-large differences between groups were observed in perceived fatigability, with the PCF group reporting greater perceived mental fatigability (12.07 ± 7.65 vs. 5.14 ± 7.34; SMD = 0.93) and perceived physical fatigability (16.86 ± 5.27 vs. 11.91 ± 8.48; SMD = 0.67) compared to the REF group (**Table 2**). In contrast, isotonic FI was similar between groups (PCF: 77.22 ± 8.74%; REF: 76.03 ± 13.58%; SMD = 0.10).

**Table 2.** Between-group comparisons of study outcomes.

| **Outcome** | **REF** | **PCF** | **Mean Difference (SE)** | **95% CI** | **SMD** |
|---|---|---|---|---|---|
| **Fatigability** |  |  |  |  |  |
| PFS Mental | 5.14 ± 7.34 | 12.07 ± 7.65 | 6.94 (3.64) | −0.96, 14.83 | 0.93 |
| PFS Physical | 11.91 ± 8.48 | 16.86 ± 5.27 | 4.95 (3.24) | −1.92, 11.82 | 0.67 |
| Isotonic FI, % | 76.03 ± 13.58 | 77.22 ± 8.74 | 1.19 (5.26) | −9.96, 12.35 | 0.10 |
| **Metacognitive beliefs** |  |  |  |  |  |
| Positive Beliefs About Worry | 7.82 ± 2.99 | 7.57 ± 2.44 | −0.25 (1.29) | −3.00, 2.51 | 0.09 |
| Uncontrollability and Danger | 7.00 ± 1.55 | 9.57 ± 3.55 | 2.57 (1.42) | −0.75, 5.89 | 1.03 |
| Cognitive Confidence | 7.73 ± 2.41 | 11.14 ± 2.27 | 3.42 (1.12) | 1.00, 5.83 | 1.45 |
| Need for Control | 9.82 ± 3.12 | 14.14 ± 6.62 | 4.32 (2.67) | −1.88, 10.53 | 0.91 |
| Cognitive Self-Consciousness | 15.45 ± 4.16 | 15.57 ± 5.56 | 0.12 (2.45) | −5.32, 5.55 | 0.02 |
| MCQ-30 total | 47.82 ± 6.90 | 58.00 ± 12.44 | 10.18 (5.14) | −1.58, 21.94 | 1.09 |
| **Negative emotional states** |  |  |  |  |  |
| Depression | 1.09 ± 2.07 | 3.71 ± 6.47 | 2.62 (2.53) | −3.39, 8.63 | 0.61 |
| Anxiety | 3.09 ± 4.59 | 11.14 ± 12.90 | 8.05 (5.07) | −3.94, 20.05 | 0.93 |
| Stress | 5.45 ± 7.85 | 9.43 ± 7.72 | 3.97 (3.76) | −4.14, 12.09 | 0.51 |
| DASS-21 total | 9.64 ± 10.76 | 24.29 ± 23.68 | 14.65 (9.52) | −7.50, 36.80 | 0.87 |
| **Strength and function** |  |  |  |  |  |
| MVIC, Nm | 167.51 ± 71.29 | 138.24 ± 46.73 | −29.27 (27.82) | −88.26, 29.73 | 0.46 |
| VO_2_peak, mL/kg/min | 21.44 ± 6.59 | 19.20 ± 4.51 | −2.24 (2.69) | −7.98, 3.50 | 0.38 |
| 6-minute walk distance, m | 421.18 ± 75.17 | 344.11 ± 55.21 | −77.07 (30.81) | −142.54, −11.60 | 1.13 |

Values are mean ± SD. n = 10 in the REF group for VO<sub>2</sub>peak (n = 11 for all other outcomes). SMD values are absolute values, and the direction of each difference is given by the mean difference (PCF − REF). For isotonic FI, lower scores indicate greater performance fatigability. Abbreviations: SMD, standardized mean difference; DASS-21, Depression Anxiety Stress Scales-21; PFS, Pittsburgh Fatigability Scale; MCQ-30, Metacognitions Questionnaire-30; FI, fatigability index; MVIC, maximal voluntary isometric contraction; VO_2_peak, peak oxygen consumption.

Among MCQ-30 domains, large differences between groups were observed in Cognitive Confidence (11.14 ± 2.27 vs. 7.73 ± 2.41; SMD = 1.45), Uncontrollability and Danger (9.57 ± 3.55 vs. 7.00 ± 1.55; SMD = 1.03), Need for Control (14.14 ± 6.62 vs. 9.82 ± 3.12; SMD = 0.91), and MCQ-30 total score (58.00 ± 12.44 vs. 47.82 ± 6.90; SMD = 1.09), with the PCF group reporting higher scores compared to the REF group.

For negative emotional states, large differences were observed in anxiety (SMD = 0.93) and DASS-21 total score (SMD = 0.87), and medium differences in depression (SMD = 0.61) and stress (9.43 ± 7.72 vs. 5.45 ± 7.85; SMD = 0.51), with higher scores reported in the PCF group versus REF group.

Strength and functional measures revealed small-to-medium differences in MVIC between groups (138.24 ± 46.73 Nm vs. 167.51 ± 71.29 Nm; SMD = 0.46) and large differences in the 6MWT (344.11 ± 55.21 m vs. 421.18 ± 75.17 m; SMD = 1.13), with the PCF group being weaker and walking less distance compared to the REF group. Peak oxygen consumption showed a small-to-medium difference between groups (19.20 ± 4.51 vs. 21.44 ± 6.59 mL/kg/min; SMD = 0.38).

### Bivariate Correlations Among Study Outcomes

Pearson correlations among perceived fatigability, performance fatigability, metacognitive domains, negative emotional states, and physical function are presented in **Table 4**, and the complete correlation matrix is provided in Supplementary Table S1. Correlations were calculated across all 18 participants (n = 17 for VO_2peak_) and therefore reflect both within-group and between-group variation. Perceived mental and physical fatigability were strongly correlated with each other (r = 0.720, 95% CI [0.382, 0.888], p < 0.001). Among the metacognitive domains, Cognitive Confidence showed the strongest associations with perceived mental fatigability (r = 0.663, 95% CI [0.284, 0.863], p = 0.003) and perceived physical fatigability (r = 0.607, 95% CI [0.195, 0.837], p = 0.008). Uncontrollability and Danger showed moderate positive correlations with perceived physical (r = 0.438, 95% CI [−0.036, 0.751], p = 0.069) and perceived mental (r = 0.366, 95% CI [−0.122, 0.711], p = 0.136) fatigability that did not reach statistical significance. The MCQ-30 total score was not significantly correlated with perceived mental (r = 0.314, p = 0.205) or physical (r = 0.414, p = 0.088) fatigability, and Positive Beliefs About Worry, Need for Control, and Cognitive Self-Consciousness were not significantly correlated with either perceived fatigability score (all |r| ≤ 0.276, all p ≥ 0.267). Negative emotional states and physical function (MVIC, 6MWT distance, and VO_2_peak) were likewise not significantly correlated with perceived mental or physical fatigability (all |r| ≤ 0.347, all p ≥ 0.159). Isotonic FI was not significantly correlated with any metacognitive domain, negative emotional state, MVIC peak torque, or 6MWT distance (all |r| ≤ 0.402, all p ≥ 0.098). Isotonic FI was, however, negatively correlated with VO_2_peak (r = −0.722, 95% CI [−0.893, −0.370], p = 0.001), indicating that participants with higher VO_2_peak had lower FI values (i.e., greater localized performance fatigability).

**Table 4.** Bivariate (Pearson) correlations of perceived mental fatigability, perceived physical fatigability, and isotonic FI with other study outcomes.

| **Model / predictor** | **B** | **SE** | **β** | **95% CI** | **p** | **Holm p** |
|---|---|---|---|---|---|---|
| Model 1:<br>Uncontrollability<br>and Danger | 0.609 | 0.755 | 0.208 | −1.001 to 2.219 | 0.433 | 0.433 |
| Group (PCF vs. REF) | 5.369 | 4.132 | 0.335 | −3.437 to 14.176 | 0.213 | — |
| Model 2:<br>Cognitive Confidence | 1.767 | 0.677 | 0.629 | 0.324 to 3.210 | **0.020** | **0.039** |
| Group (PCF vs. REF) | 0.900 | 3.859 | 0.056 | −7.325 to 9.124 | 0.819 | — |

REF = 0 and PCF = 1. Model 1: R<sup>2</sup> = 0.221, adjusted R<sup>2</sup> = 0.118, F(2,15) = 2.13, p = 0.153. Model 2: R<sup>2</sup> = 0.441, adjusted R<sup>2</sup> = 0.367, F(2,15) = 5.93, p = 0.013. Holm correction was applied only to the two metacognitive predictor tests. HC3 sensitivity analysis for Cognitive Confidence: B = 1.767, robust SE = 0.756, 95% CI [0.157, 3.377], p = 0.034.

Of the 120 pairwise correlations examined, 23 had unadjusted p < 0.05, compared with approximately 6 expected by chance. After Holm adjustment across all 120 tests, only correlations among arithmetically related or conceptually overlapping scores (Need for Control with MCQ-30 total; depression, anxiety, and stress with the DASS-21 total; depression with anxiety; and depression with Uncontrollability and Danger) remained significant. The correlation between perceived mental and physical fatigability (Holm-adjusted p = 0.084) and the correlation between Cognitive Confidence and perceived mental fatigability (Holm-adjusted p = 0.293) did not meet this stringent criterion but met a false discovery rate criterion (Benjamini–Hochberg q = 0.011 and 0.025, respectively). These correlations should therefore be interpreted as exploratory and hypothesis-generating. Exploratory within-group correlations are provided in Supplementary Table S2; because of the small group sizes (PCF, n = 7; REF, n = 11), these had very wide confidence intervals and should not be interpreted as evidence for or against group-specific associations.

### Perceived and Performance Fatigability

Isotonic FI was not significantly associated with perceived mental (r = −0.216, 95% BCa CI [−0.666, 0.321], p = 0.389) or perceived physical (r = −0.282, 95% BCa CI [−0.719, 0.416], p = 0.257) fatigability. Spearman correlations yielded the same overall interpretation. Thus, despite greater perceived fatigability in the PCF group compared to the REF group, objective performance fatigability of the knee extensors was similar between groups and showed little association with perceived fatigability.

### Metacognition and Perceived Mental Fatigability

After adjustment for group, Uncontrollability and Danger was not associated with perceived mental fatigability (B = 0.609, β = 0.208, 95% CI [−1.001, 2.219], unadjusted p = 0.433, Holm-adjusted p = 0.433). The model explained 22.1% of the variance in perceived mental fatigability (R² = 0.221; adjusted R² = 0.118; F(2,15) = 2.13, p = 0.153; **Table 3**). In contrast, Cognitive Confidence remained positively associated with perceived mental fatigability after adjustment for group (B = 1.767, β = 0.629, 95% CI [0.324, 3.210], unadjusted p = 0.020; Holm-adjusted p = 0.039). The model explained 44.1% of the variance in perceived mental fatigability (R² = 0.441; adjusted R² = 0.367; F(2,15) = 5.93, p = 0.013; **Table 3**). Group was not independently associated with perceived mental fatigability in either model.

**Table 3.** Group-adjusted regression models predicting perceived mental fatigability.

| **Variable** | **PFS Mental, r [95% CI]** | **PFS Physical, r [95% CI]** | **Isotonic FI, r [95% CI]** |
|---|---|---|---|
| **Fatigability** |  |  |  |
| PFS Mental | — | 0.720 [0.382, 0.888]*** | −0.216 [−0.620, 0.279] |
| PFS Physical | 0.720 [0.382, 0.888]*** | — | −0.282 [−0.662, 0.213] |
| Isotonic FI | −0.216 [−0.620, 0.279] | −0.282 [−0.662, 0.213] | — |
| **Metacognitive beliefs** |  |  |  |
| Positive Beliefs About Worry | −0.040 [−0.498, 0.435] | 0.148 [−0.343, 0.575] | −0.368 [−0.712, 0.120] |
| Uncontrollability and Danger | 0.366 [−0.122, 0.711] | 0.438 [−0.036, 0.751] | 0.266 [−0.229, 0.652] |
| Cognitive Confidence | 0.663 [0.284, 0.863]** | 0.607 [0.195, 0.837]** | 0.144 [−0.347, 0.572] |
| Need for Control | 0.103 [−0.382, 0.544] | 0.276 [−0.219, 0.658] | 0.206 [−0.289, 0.614] |
| Cognitive Self-Consciousness | −0.010 [−0.474, 0.459] | −0.095 [−0.538, 0.389] | 0.054 [−0.423, 0.508] |
| MCQ-30 total | 0.314 [−0.179, 0.681] | 0.414 [−0.066, 0.738] | 0.138 [−0.352, 0.568] |
| **Negative emotional states** |  |  |  |
| Depression | 0.219 [−0.276, 0.622] | 0.347 [−0.143, 0.700] | 0.175 [−0.318, 0.593] |
| Anxiety | 0.128 [−0.360, 0.561] | 0.062 [−0.417, 0.514] | 0.011 [−0.458, 0.476] |
| Stress | 0.235 [−0.261, 0.632] | −0.021 [−0.483, 0.451] | 0.234 [−0.261, 0.632] |
| DASS-21 total | 0.223 [−0.272, 0.625] | 0.108 [−0.378, 0.547] | 0.151 [−0.340, 0.577] |
| **Strength and function** |  |  |  |
| MVIC | −0.153 [−0.578, 0.338] | 0.083 [−0.399, 0.530] | −0.402 [−0.732, 0.080] |
| 6-minute walk distance | −0.338 [−0.695, 0.153] | −0.172 [−0.591, 0.321] | −0.091 [−0.535, 0.392] |
| VO<sub>2</sub>peak | 0.068 [−0.427, 0.531] | 0.243 [−0.269, 0.648] | −0.722 [−0.893, −0.370]** |

Values are Pearson r [95% CI] (Fisher z). n = 18 for all correlations except those involving VO<sub>2</sub>peak (n = 17). \*p < 0.05, \*\*p < 0.01, \*\*\*p < 0.001, unadjusted for multiple comparisons. Positive correlations with isotonic FI indicate less performance fatigability; negative correlations indicate greater performance fatigability. Abbreviations: PFS, Pittsburgh Fatigability Scale; FI, fatigability index; MCQ-30, Metacognitions Questionnaire-30; DASS-21, Depression Anxiety Stress Scales-21; MVIC, maximal voluntary isometric contraction; 6MWT, 6-minute walk test; VO<sub>2</sub>peak, peak oxygen consumption.

Residual diagnostics suggested a deviation from normality in the Uncontrollability and Danger model (Shapiro–Wilk p = 0.038) and borderline evidence of heteroskedasticity in the Cognitive Confidence model (Breusch–Pagan p = 0.091; White p = 0.087), so HC3 robust inference was examined as a sensitivity analysis. The Cognitive Confidence association was similar using robust standard errors (B = 1.767, robust 95% CI [0.157, 3.377], p = 0.034), and the Uncontrollability and Danger association remained nonsignificant (B = 0.609, robust 95% CI [−0.972, 2.190], p = 0.425). No problematic multicollinearity (variance inflation factors ≤ 1.56) or influential observations (Cook’s distance ≤ 0.34) were identified.

## DISCUSSION

This study explored potential differences in perceived fatigability, performance fatigability, and metacognitive beliefs, and their associations, in U.S. Veterans with and without PCF. Our principal findings were that Veterans with PCF reported greater perceived mental and physical fatigability despite similar objective performance fatigability, and showed large differences in metacognitive domains of lack of cognitive confidence and uncontrollability and danger compared to Veterans without persistent fatigue following SARS-CoV-2 infection. Of the metacognitive domains evaluated in regression models, lack of cognitive confidence was associated with perceived mental fatigability. These findings suggest that metacognitive beliefs, particularly lack of cognitive confidence, may be related to perceived mental fatigability among older Veterans with prior SARS-CoV-2 infection and warrant further investigation as potential targets for interventions aimed at reducing fatigue-related symptom burden.

In the present study, the mean perceived physical fatigability score of Veterans with PCF on the Pittsburgh Fatigability Scale (16.86) was above the threshold for elevated perceived fatigability, and their mean mental fatigability score (12.07) approached the threshold, whereas the mean scores for the REF group were below both thresholds (mental: 5.14 and physical: 11.91). Perceived fatigability is suggested to be influenced by homeostatic factors involved in activity regulation based on metabolic and neural feedback, and psychological factors that influence feelings.^13,31^ In line with proposed conceptual models of fatigability^10,13^, psychological factors influencing perceived fatigability include metacognitive beliefs that refer to the psychological structures, knowledge, and processes involved in the monitoring and control of one’s own cognition and actions.^22^ In the context of perceived fatigability, metacognition describes the monitoring and appraisal of sensations perceived during activity, as well as one’s confidence in their ability to continue in their current physiological state.^32,33^ Veterans with PCF reported higher levels of Uncontrollability and Danger (SMD = 1.03), and lack of cognitive confidence (SMD = 1.45). Interestingly, the model including group and lack of cognitive confidence explained more than 40% of the variance in perceived mental fatigability in the present study. Diminished cognitive confidence accompanies expectations of greater effort, interpretations of physiological states, and ability to sustain activity.^19–21^ Taken together, these results suggest that metacognitive beliefs, and specifically lack of cognitive confidence, may be related to heightened perceived fatigability in adults with persistent fatigue following SARS-CoV-2 infection.

The bivariate correlations provide additional context for these findings. Cognitive Confidence was the metacognitive domain most strongly correlated with perceived fatigability, and the association was evident for both perceived mental (r = 0.66) and perceived physical (r = 0.61) fatigability. Uncontrollability and Danger showed moderate positive correlations with both scores (r = 0.37–0.44), although neither correlation was statistically significant, whereas the MCQ-30 total score was only weakly to moderately correlated with either score (r = 0.31–0.41, p ≥ 0.088). This pattern suggests that specific beliefs about the reliability of one’s own cognition, rather than global metacognitive dysfunction, may be more closely related to perceived fatigability. It is consistent with reports in chronic fatigue syndrome that reduced cognitive confidence and beliefs about the need to control thoughts are associated with fatigue severity.^20,21,25^ In contrast to those reports, Need for Control was not related to either perceived fatigability score in our sample (r = 0.10 and 0.28). That Cognitive Confidence correlated with perceived physical as well as perceived mental fatigability, and that the two Pittsburgh Fatigability Scale subscales were themselves strongly correlated (r = 0.72), may indicate that these perceptions share a common appraisal process. This would be in line with proposals that perceived fatigability reflects a metacognitive inference about one’s capacity to sustain activity rather than a modality-specific signal.^19–21^

Negative emotional states were not significantly correlated with either perceived fatigability score (|r| ≤ 0.35), nor were 6-minute walk distance or MVIC peak torque (|r| ≤ 0.34), even though anxiety and walking distance showed large standardized differences between groups. Given the sample size, these null correlations should be interpreted cautiously, but they provide no evidence that the greater perceived fatigability in the PCF group was simply a by-product of greater emotional distress or poorer walking capacity. Uncontrollability and Danger, however, was strongly correlated with depressive (r = 0.76) and anxiety (r = 0.53) symptoms, consistent with the established link between dysfunctional metacognitive beliefs and emotional distress,^24^ whereas Cognitive Confidence showed weaker, nonsignificant correlations with these measures (r = 0.34–0.44). This overlap raises the possibility that the association between Uncontrollability and Danger and perceived fatigability partly reflects emotional distress, which we could not evaluate with 18 participants. Finally, because these correlations pooled both groups, they partly reflect between-group differences. Within-group correlations were imprecise (Supplementary Table S2): Cognitive Confidence was strongly related to perceived mental fatigability in the REF group (r = 0.85) but not in the PCF group (r = 0.07), and we therefore cannot determine whether the pooled association is driven by one group.

Reduced volumes of the right hippocampus, thalamus, and posterior cingulum, as well as the bilateral amygdala, may have implications for cognitive and emotional functioning. The hippocampus is integral to episodic memory and memory consolidation^34^, whereas the thalamus contributes to attentional control, cognitive flexibility, and the integration of information across distributed neural networks.^35,36^ The cingulum bundle facilitates communication among cortical and limbic structures involved in memory and executive functioning^37^, while the amygdala plays an important role in emotional processing, emotional learning, and the modulation of attention and memory.^38^ Structural alterations in these regions may therefore be relevant to subjective cognitive difficulties and perceived fatigability. For example, higher perceived mental fatigability has been found to be associated with smaller right hippocampus, thalamus, and posterior cingulum and bilateral amygdala whereas higher perceived physical fatigability was associated with smaller right putamen and bilateral thalamus.^26^ Notably, previous neuroimaging research has identified structural brain changes following SARS-CoV-2 infection.^39^ However, whether the observed regional volume differences contribute to persistent fatigue, reduced cognitive confidence, or discrepancies between perceived and objectively measured cognitive performance remains to be determined.

Despite the PCF group reporting greater perceived fatigability and being moderately weaker compared to the REF group, no differences were observed in isotonic performance fatigability between groups. The lack of difference in isotonic performance fatigability in older Veterans with PCF, and dissociation between performance fatigability and perceived fatigability, corroborates findings from Fietsam et al.^16^ in younger adults with PCF. However, Almeida et al.^17^ found that adults with severe COVID (requiring hospitalization) experienced greater performance fatigability compared to adults without prior SARS-CoV-2 infection. The contrasting results in performance fatigability may be explained by differences in methods used to quantify changes in knee extensor torque in that the current protocol and that of Fietsam et al.^16^ used dynamic contractions whereas Almeida et al.^17^ used isometric contractions. The multi-system nature of SARS-CoV-2 and the continuum of PCC severity may also contribute to the heterogeneity in performance fatigability observed in this population.

Consistent with the lack of group difference in isotonic FI, performance fatigability was not significantly correlated with perceived mental (r = −0.22) or physical (r = −0.28) fatigability, and was largely unrelated to metacognitive beliefs and negative emotional states (|r| ≤ 0.37). Together with prior reports,^16–18^ this supports the view that perceived and performance fatigability capture distinct dimensions that cannot be inferred from one another, and that performance on a single laboratory fatigue task does not necessarily reflect how fatigable a person feels. The one notable correlate of isotonic FI was VO_2_peak (r = −0.72), with a weaker, nonsignificant tendency in the same direction for MVIC peak torque (r = −0.40). Higher aerobic capacity and strength were therefore associated with lower FI, that is, with a greater relative decline in torque. This runs counter to the expectation that fitter individuals are less fatigable, although the VO_2_peak association was robust to a rank-based analysis (Spearman ρ = −0.67) and to the removal of any single participant (r = −0.63 to −0.78). One possible explanation is that, because the isotonic load was set at 20% of each participant’s MVIC, stronger and fitter participants worked at higher absolute loads and may have produced greater torque early in the set, leaving more room for relative decline. This explanation is speculative. The association was stronger in the REF group (r = −0.84) than in the PCF group (r = −0.45), was not hypothesized, and should be considered hypothesis-generating.

### Clinical Implications

Assessment of perceived mental fatigability may be enriched by considering beliefs about cognitive functioning alongside objective physical and cognitive performance measures. Such measures may complement aspects of the fatigue experience, including anticipated difficulty during everyday activities and confidence in sustaining everyday activities. The association between Cognitive Confidence and perceived mental fatigability also generates questions about whether interventions that address beliefs about cognitive functioning might positively alter perceived fatigability. However, the present study did not test an intervention and cannot establish that changing metacognitive beliefs would improve symptoms. Future trials of cognitive behavioral, metacognitive, or other approaches should assess both patient-reported fatigability and objective functional outcomes, while considering possible adverse responses to exertion and individual differences in symptom burden.

### Limitations

Several limitations should be considered. The sample was small, consisted predominantly of male U.S. Veterans aged 50 years or older, and was not powered to estimate small effects precisely or support broad generalization. Confidence intervals for most between-group differences were wide and included zero, so the between-group findings should be considered preliminary. The sample size also precluded reliable examination of associations within each group separately (PCF, n = 7; REF, n = 11). Exploratory within-group correlations (Supplementary Table S2) had very wide confidence intervals, and the association between Cognitive Confidence and perceived mental fatigability observed in the pooled sample was not evident within the PCF group (r = 0.07) but was within the REF group (r = 0.85); given the small samples, these differences cannot be interpreted with confidence, and the extent to which metacognitive beliefs relate to perceived fatigability specifically in people with PCF remains unknown. The cross-sectional design precludes temporal or causal inference. The two group-adjusted metacognitive models were exploratory; although the Cognitive Confidence association met the Holm-adjusted threshold, its confidence interval was wide, and robust inference alone did not address multiple comparisons. Both the PFS and MCQ-30 are self-report measures, so shared-method variance, common response tendencies, and negative appraisals may contribute to their association. Group assignment was partly defined by persistent post-COVID fatigue, making between-group perceived-fatigability contrasts not fully independent of the defining clinical feature. Adjustment was limited to group, and possible confounding by negative emotional states, body weight, physical function, or unmeasured characteristics remains. Finally, we did not include an objective cognitive performance measure, and localized isotonic knee-extension testing cannot represent all forms of physical, cognitive, or everyday-life performance fatigability.

## Conclusion

In conclusion, dysfunctional beliefs concerning cognitive confidence were associated with greater perceived mental fatigability in older Veterans with prior SARS-CoV-2 infection after adjustment for PCF group status and correction for the two metacognitive predictor tests. Although PCF participants showed higher perceived fatigability and large descriptive differences in selected metacognitive domains, localized isotonic performance fatigability was similar between groups and showed limited correspondence with perceived fatigability. Because of the small sample, it was not possible to determine whether these associations hold within each group separately. These exploratory findings suggest the value of distinguishing perceived fatigability, task-specific performance fatigability, and beliefs concerning cognitive functioning within a multidimensional framework. Larger longitudinal studies with objective cognitive and physical performance assessments are needed to establish whether metacognitive beliefs precede, follow, or accompany persistent mental fatigability after COVID-19.

## Data Availability

Data will not be shared with outside entities.

## Notes

### Competing Interest Statement

The authors have declared no competing interest.

### Clinical Trial

NCT05699538

### Author Declarations

The study was approved by the Washington DC VA Medical Center (DC VAMC) Institutional Review Board (IRB) and Research and Development (R&D) Committees before research activities began (IRB #1728318).

### Funding

- VA Small Projects in Rehabilitation Research (SPiRE) (J.M.G.): I21RX004371

